# The Effect of White Matter Disruption by Brain Metastases on Neurological Deficits and Survival

**DOI:** 10.64898/2026.12.13.26370378

**Authors:** Joseph I. Turner, Ariel Arias, Nikhil Mummaneni, Eric K. Oermann, Douglas Kondziolka

**Affiliations:** NYU Grossman School of Medicine, New York, New York, USA; Department of Neurological Surgery, NYU Langone Health, New York, New York, USA; Global AI Frontier Lab, New York University, New York, NY, USA; Department of Radiology, NYU Langone Health, New York, NY, USA; Center for Data Science, New York University, New York, NY, USA; Neuroscience Institute, NYU Langone Health, New York, NY, USA; Department of Radiation Oncology, NYU Grossman School of Medicine, New York, NY, USA; Laura and Isaac Perlmutter Cancer Center, NYU Langone Health, New York, NY, USA

**Author notes:** **Corresponding Authors** Joseph I. Turner 550 First Avenue, New York, NY 10016, US **email:**. **Author Contributions:** J.I.T. conceived the study, performed the analyses, and wrote the manuscript. A.A. and N.M. performed data collection, analysis, and critical feedback on manuscript. E.K.O. and D.K. supervised the work, contributed to interpretation, and provided data. All authors reviewed and approved the final manuscript. **Details of Previous Publication:** This manuscript was submitted as a preprint to medRxiv on December 13, 2026 (Manuscript ID: 370378; DOI pending). Portions of this work were presented as an oral presentation at the Congress of Neurological Surgeons (CNS) Annual Meeting, Washington, DC, November 2026.

**Keywords:** brain metastases, structural disconnection, connectome, corticospinal tract, lesion-symptom mapping, neurological deficits, stereotactic radiosurgery, lesion network mapping

## Abstract

**Background:** Focal neurological deficits are common in patients with brain metastases (BMs) and lower performance status, but whether the white matter pathways that BMs disrupt relate to deficits and survival remains unclear.

**Methods:** In 904 patients with BMs treated with Gamma Knife radiosurgery, lesions were mapped onto a normative structural connectome to estimate disruption to 80 white matter tracts. Tract disruption was related to six pre-treatment deficits with logistic regression adjusted for lesion volume and false discovery rate (FDR) correction, and tract disruption scores were tested in an independent cohort. Six-month mortality and overall survival were analyzed with models adjusted for age and lesion volume.

**Results:** Overall, 252 patients (27.9%) had a pre-treatment deficit. Motor, sensory, visual and balance deficits were associated with disruption to specific white matter pathways (all p_FDR_ ≤ 0.036), including the corticospinal tract (CST) for motor deficits (volume-adjusted risk ratio 3.39, 95% CI 2.26-5.07). In the independent cohort, tract disruption scores predicted balance (AUC 0.85) and motor deficits (AUC 0.70). Of 80 tracts, only the CST was associated with 6-month mortality (p_FDR_ = 0.008). CST involvement was associated with shorter survival (median 21.4 vs 37.4 months; age- and volume-adjusted HR 1.48, 95% CI 1.16-1.88).

**Conclusion:** In patients with BMs, white matter disruption estimated from routine radiosurgery planning localized deficits to specific pathways and predicted deficits in an independent cohort. CST disruption was associated with shorter survival.

## INTRODUCTION

Brain metastases (BMs) are the most common intracranial tumor in adults, outnumbering primary brain tumors by approximately 10 to 1.^1^ Focal neurological deficits are present in approximately 40% of patients^2^ and lower Karnofsky performance status, an established prognostic factor for survival.^2,3^ Progressive focal deficits also contribute to CNS-related deaths, although mortality is more commonly due to extracranial disease progression.^4^ Which deficits a metastasis causes, and whether they carry prognostic weight, likely depends on the pathways it disrupts.

Disconnection mapping relates lesion locations to the functional^5^ and structural^6,7^ networks they disrupt, extending lesion-symptom mapping beyond location alone,^8,9^ and is increasingly relevant to neurosurgical planning.^10–12^ These methods were developed mainly in stroke, where injury is acute and ischemic rather than the gradual mass effect and edema of BMs,^13^ so findings may not transfer.^14^ In BMs, baseline neurocognitive impairment correlates with tumor volume and predicts survival,^15^ but to our knowledge no study has related the white matter pathways that BMs disrupt to deficits or survival in a large cohort.

Here, in 904 patients with BMs, we (1) identified white matter tracts whose disruption is associated with specific deficits independent of lesion volume; (2) tested whether tract disruption predicts deficits in an independent cohort; and (3) determined whether disruption of these tracts is associated with survival beyond the deficits themselves.

## METHODS

### Study population

We studied patients with brain metastases treated with Gamma Knife radiosurgery at NYU Langone Health from the NYUMets dataset, whose clinical and imaging characteristics have been described previously.^4,16–18^ Patients with a pre-treatment planning MRI with lesion contours and a pre-treatment neurological assessment were included (n = 904). Six focal deficits documented before treatment were analyzed: motor, sensory, balance, visual, memory and cognitive (concentration or other cognitive deficit, analyzed separately from memory). A deficit was coded as present if documented and as absent otherwise. Age at diagnosis, primary tumor type, number of lesions, KPS at the index treatment, cause of death and follow-up were obtained from the clinical record.

### Lesion registration and tract disruption mapping

Lesions contoured on the planning MRI were converted to binary masks and registered to the MNI152 template^19^ with EasyReg,^20^ as described previously.^17^ Lesion volume was the voxel count of each patient’s combined mask. Masks were overlaid onto the HCP-842 population-averaged tractogram (144,715 streamlines),^21^ and streamlines intersecting the lesion were labeled as disrupted using MRtrix3.^22^ Streamlines were assigned to tracts using the HCP-842 tract atlas, with left and right tracts as separate entries. For each patient and tract, tract disruption was the fraction of the tract’s streamlines that intersected the patient’s lesions; for example, a tract with 1,000 streamlines, 150 of which passed through the lesion, had a disruption of 0.15 (formally, d_ij_ = |S_ij_| / |S_j_|, where S_j_ is the set of streamlines in tract j and S_ij_ the subset intersecting patient i’s lesions).

### Tract-deficit associations

For each deficit and tract, we fit a logistic regression with the deficit as the outcome and tract disruption as the predictor, adjusted for lesion volume (z-scored). Tracts were tested if disruption varied across patients. Wald tests were corrected across tracts within each deficit using the Benjamini-Hochberg procedure;^23^ tracts with p_FDR_ < 0.05 and a positive coefficient were considered significant.

To describe effect sizes, we selected the three tracts per deficit with the largest volume-adjusted z statistics, whether or not significant, treating left and right components as one tract and considering only tracts involved in at least 20 patients and spared in at least 20. A lesion involved a tract when more than 5% of its streamlines were disrupted in either hemisphere. For deficits with at least one significant tract, we compared deficit risk between patients with and without involvement using risk ratios (log-method 95% CI, Fisher exact test) and volume-adjusted risk ratios from modified Poisson regression with robust standard errors,^24^ repeated at involvement thresholds of any disrupted streamline, 1%, 5%, 10% and 25%.

### External validation

Tract disruption scores were tested in an independent public cohort of 40 patients treated with radiosurgery, 5 of whom received a second course, yielding 45 treatment courses, each with its own lesion contours and pre-treatment deficit assessment.^25^ After processing as above, each tract’s coefficient from the discovery cohort was assigned to its streamlines, and each score was the sum of these values over the disrupted streamlines; no parameters were re-estimated. Discrimination was assessed with the area under the receiver operating characteristic curve (AUC), with 95% CIs from 2,000 stratified bootstrap resamples and a one-sided Mann-Whitney U test of AUC > 0.5.

### Mortality and survival

Six-month mortality was analyzed in patients who died within 6 months or were followed for at least 6 months. Tract associations were tested as above, adjusted for lesion volume and age (both z-scored). In sensitivity analyses, the tract analysis was repeated for 12-month mortality and for overall survival with a Cox proportional hazards model for each tract, with Benjamini-Hochberg correction across tracts. Overall survival was measured from the index Gamma Knife treatment to death, with censoring at last contact. Patients with and without involvement of the significant mortality tract were compared with Kaplan-Meier estimates, the log-rank test and Cox models adjusted for age and lesion volume. Each deficit’s association with survival was estimated with the same adjustment, with correction across the six deficits. To test whether tract involvement was associated with survival independently of motor deficit, both were entered in the same model and nested models were compared with likelihood-ratio tests.

The corticospinal tract (CST) model was separately adjusted for the number of lesions, KPS and primary tumor type (types with fewer than 20 patients pooled), and stratified by primary tumor type; a likelihood-ratio test of CST-by-type interaction terms tested whether the association differed between types. To estimate the added prognostic value of CST involvement, a clinical Cox model of age, KPS and primary tumor type was compared with the same model plus CST involvement using a likelihood-ratio test and Harrell’s C-index, with 95% CIs from 1,000 bootstrap resamples and bootstrap correction for optimism. Tracts were also screened for association with KPS below 70 as for deficits (adjusted for age and lesion volume), and causes of death were compared by CST involvement with chi-square tests.

### Statistical analysis

Tests were two-sided with α = 0.05 unless stated otherwise. Analyses were performed in Python (statsmodels, scikit-learn, SciPy, NiBabel) and figures were produced in R (ggplot2, survival).

### Ethics and Data Availability

NYUMets and PROTEAS datasets are publicly available and de-identified,^16,25^ so their analysis required no institutional review board (IRB) approval. This study follows STROBE reporting guidelines and was conducted in accordance with the Declaration of Helsinki. Code for disruption mapping and all analyses will be made available on GitHub upon publication.

## RESULTS

### Cohort and deficits

We analyzed 904 patients with brain metastases treated with Gamma Knife radiosurgery.^4,16–18^ Before treatment, 252 patients (27.9%) had at least one focal neurological deficit: motor (91 patients, 10.1%), balance (60, 6.6%), sensory (48, 5.3%), memory (47, 5.2%), visual (37, 4.1%) and other cognitive deficits (31, 3.4%).

### Specific white matter pathways are associated with specific deficits

For each patient, we estimated which white matter pathways the metastasis disrupted by placing the lesion in a normative atlas of white matter connections and identifying the fibers passing through it (Figure 1). This atlas (HCP-842) averages high-resolution diffusion MRI from 842 healthy young adults in the Human Connectome Project, with fiber pathways labeled by neuroanatomists into 80 named tracts, most with separate left and right components.^21^ Each tract consists of hundreds to thousands of streamlines, the computational representations of fiber trajectories, so disruption to a tract can be quantified as the fraction of its streamlines that pass through the lesion. Because the atlas represents white matter organization conserved across individuals, it allows disruption to be estimated without patient-specific diffusion imaging, an approach widely used to map deficits after stroke.^6,7^

**Figure 1.**
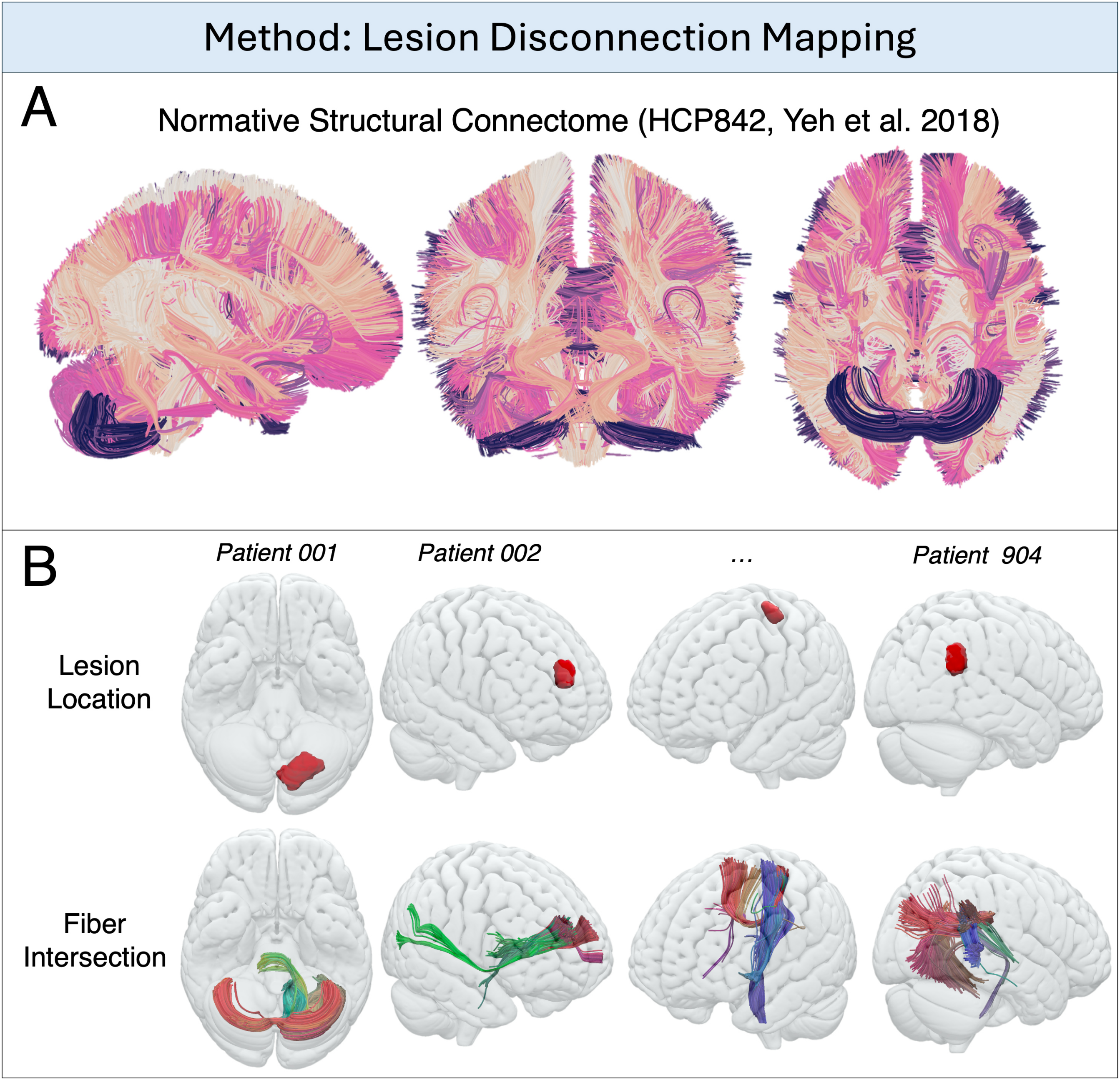
Lesion disconnection mapping. **(A)** Normative structural connectome derived from 842 Human Connectome Project participants (HCP-842). **(B)** Each patient’s lesion (top) was registered to MNI152 space and overlaid in the connectome; streamlines intersecting the lesion were identified as disrupted (bottom). Four example patients are shown.

We then asked, for each deficit, which tracts were more damaged in patients with that deficit than in those without, after accounting for lesion size. Four of the six deficits were associated with disruption to specific pathways (Figure 2; all p_FDR_ ≤ 0.036): motor deficits with the corticospinal tract, parietopontine tract^26–28^ and superior longitudinal fasciculus; sensory deficits with the parietopontine tract, medial lemniscus and spinothalamic tract; visual deficits with the vertical occipital fasciculus, inferior longitudinal fasciculus and optic radiation; and balance deficits with the middle, inferior and superior cerebellar peduncles. Memory and cognitive deficits had no tract associations that survived correction, although the strongest were anatomically plausible: the fornix for memory deficits (p = 0.002, p_FDR_ = 0.099) and the anterior commissure for cognitive deficits (p = 0.003, p_FDR_ = 0.12).

**Figure 2.**
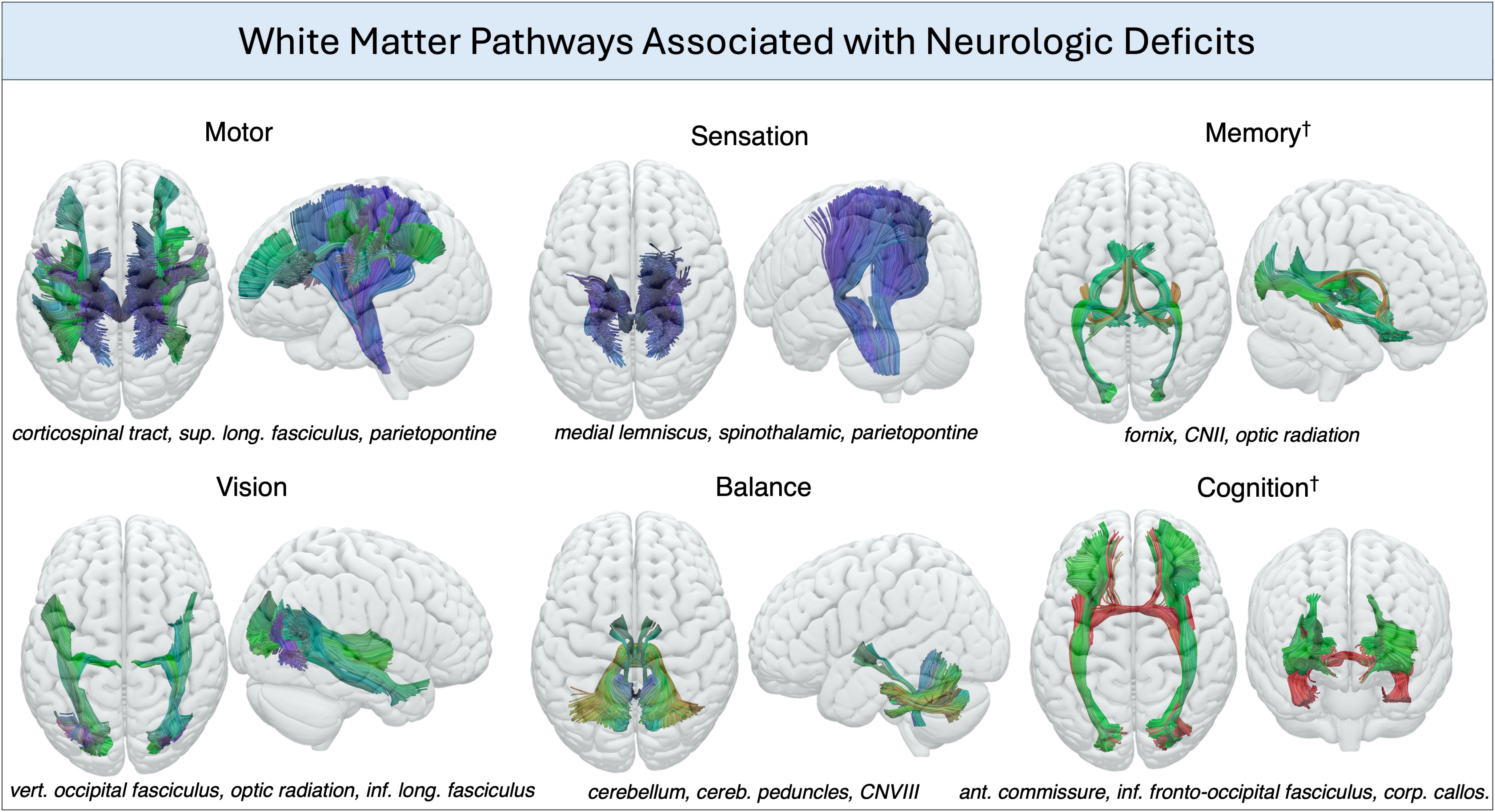
White matter tracts associated with neurological deficits. For each deficit, the three tracts with the strongest association between tract damage and deficit, adjusted for lesion volume, are shown. Left and right tracts are pooled. All displayed tracts reached FDR corrected p < 0.05 except those marked †, which did not reach significance and are shown as the top three by effect size.

Patients with involvement of the top tract for each deficit had a 2.7- to 4.5-fold higher risk of that deficit after adjustment for lesion volume (motor, corticospinal tract: risk ratio [RR] 3.39, 95% CI 2.26-5.07; sensory, parietopontine tract: RR 4.16, 2.36-7.34; visual, vertical occipital fasciculus: RR 4.48, 2.41-8.33; balance, middle cerebellar peduncle: RR 2.65, 1.59-4.43). Risk rose with the extent of damage (Figure 3): motor deficits were present in 4.7% of patients without corticospinal tract disruption and 27.8% of those with more than a quarter of the tract disrupted, with corresponding values of 2.6% and 23.6% for visual deficits and the vertical occipital fasciculus, and 4.6% and 25.0% for balance deficits and the middle cerebellar peduncle.

**Figure 3.**
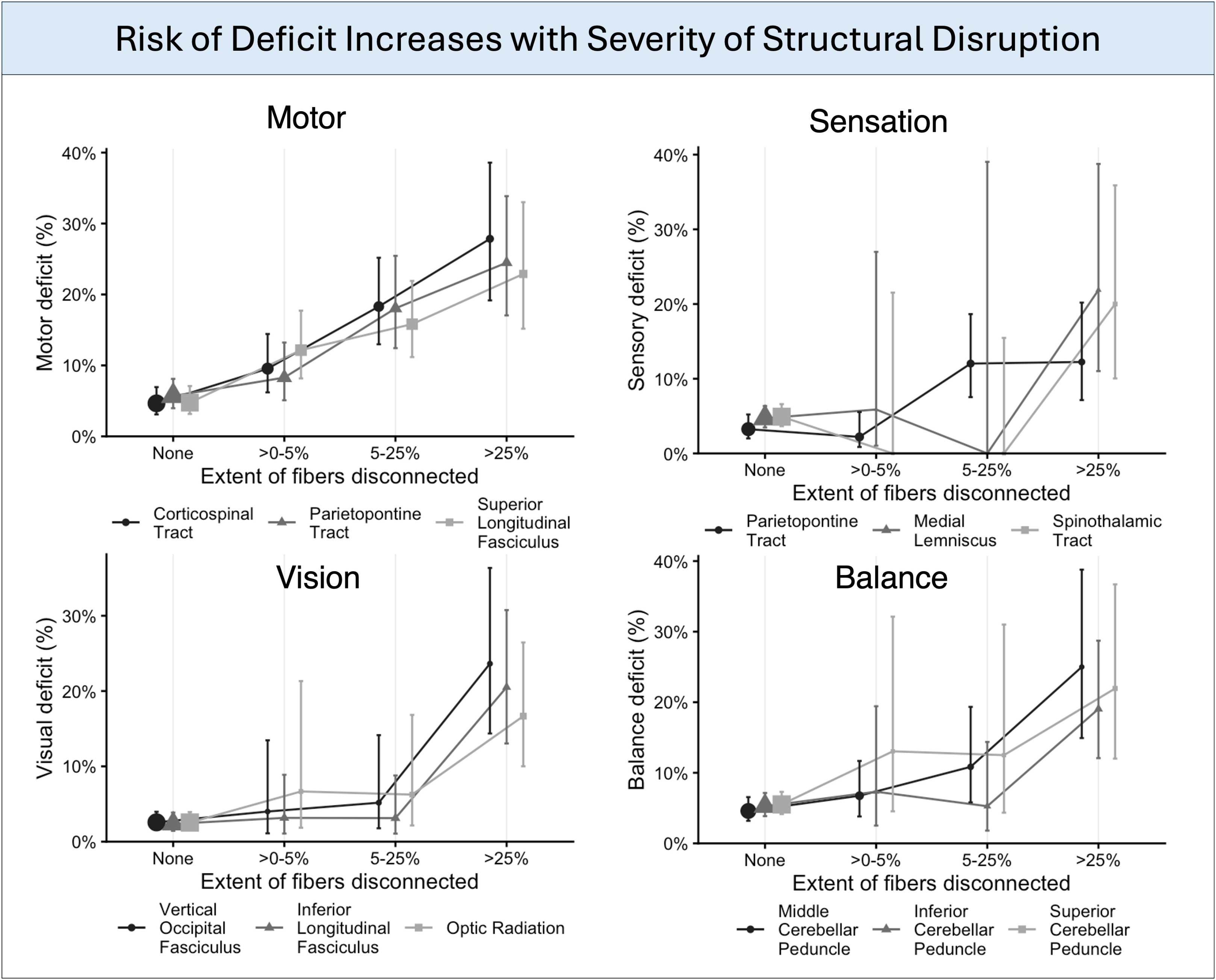
Deficit risk by extent of tract disruption. Proportion of patients with each deficit by the fraction of the tract’s streamlines disrupted (more affected hemisphere), for the top three tracts per deficit. Error bars are Wilson 95% CIs; point size is proportional to the number of patients in each bin.

### Tract disruption predicts deficits in an independent cohort

To test whether these associations generalize, we scored an independent cohort of 45 treatment courses in 40 patients^25^ using tract weights from our cohort without refitting. The score discriminated balance deficits (7 of 45; AUC 0.85, 95% CI 0.61-0.99, p = 0.001) and motor deficits (8 of 45; AUC 0.70, 95% CI 0.50-0.86, p = 0.044) (Figure 4). Other deficits occurred in fewer than 5 patients and were not tested.

**Figure 4.**
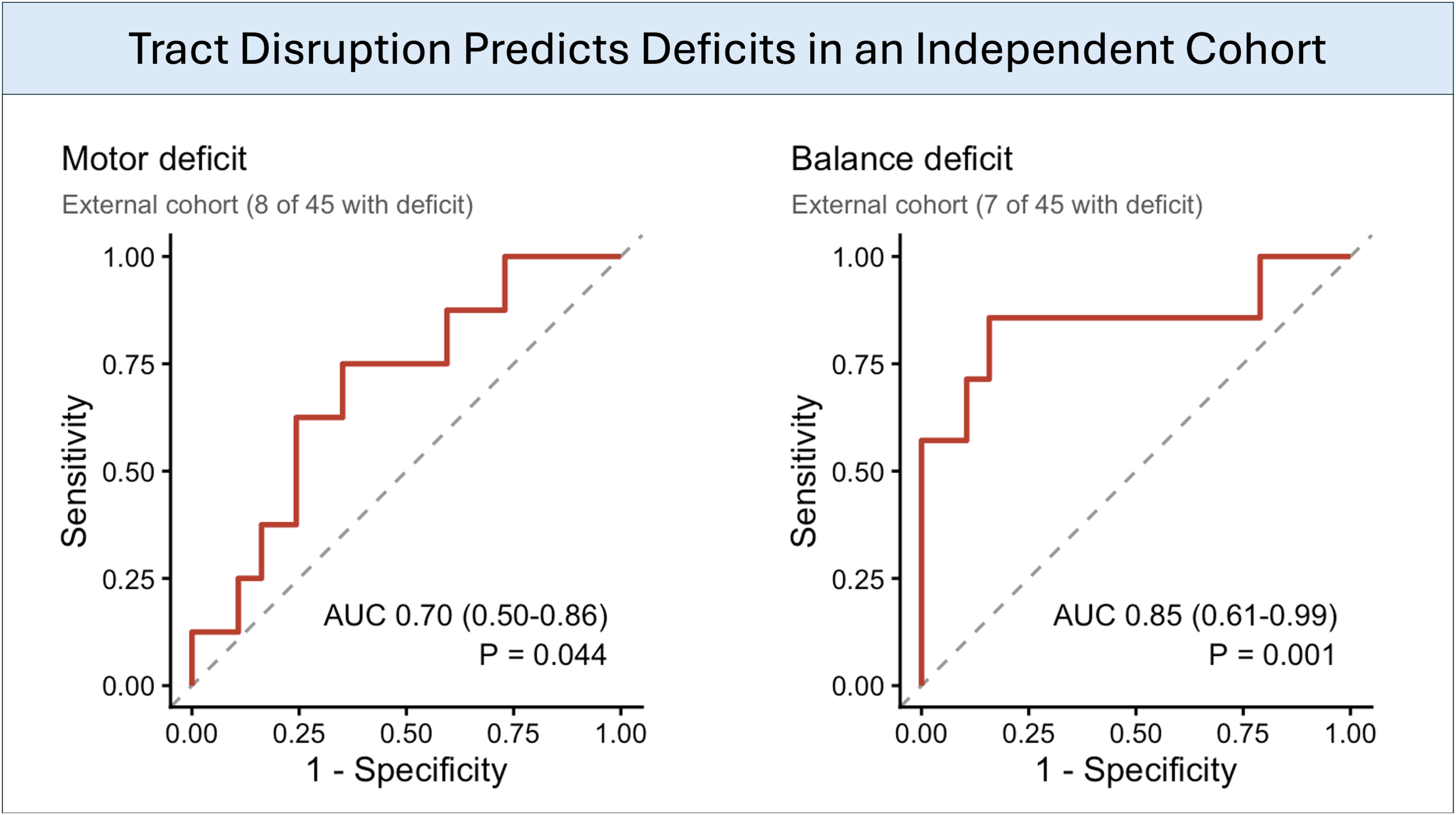
External validation. Receiver operating characteristic curves for tract disruption scores in an independent cohort of 45 brain metastasis cases. Scores were computed from discovery-cohort tract coefficients without re-estimation. AUC 95% CIs are from 2,000 stratified bootstrap resamples; P values are from one-sided Mann-Whitney U tests. Only motor and balance deficits were sufficiently prevalent to test.

### Corticospinal tract disruption is associated with poor survival beyond motor deficits

Over a median follow-up of 11.9 months, 367 of 904 patients died. Among the four deficits in Figure 5A, only motor deficits were associated with shorter survival after adjustment for age and lesion volume (hazard ratio [HR] 1.39, 95% CI 1.00-1.94, p = 0.049), and this association did not survive correction across the six deficits.

**Figure 5.**
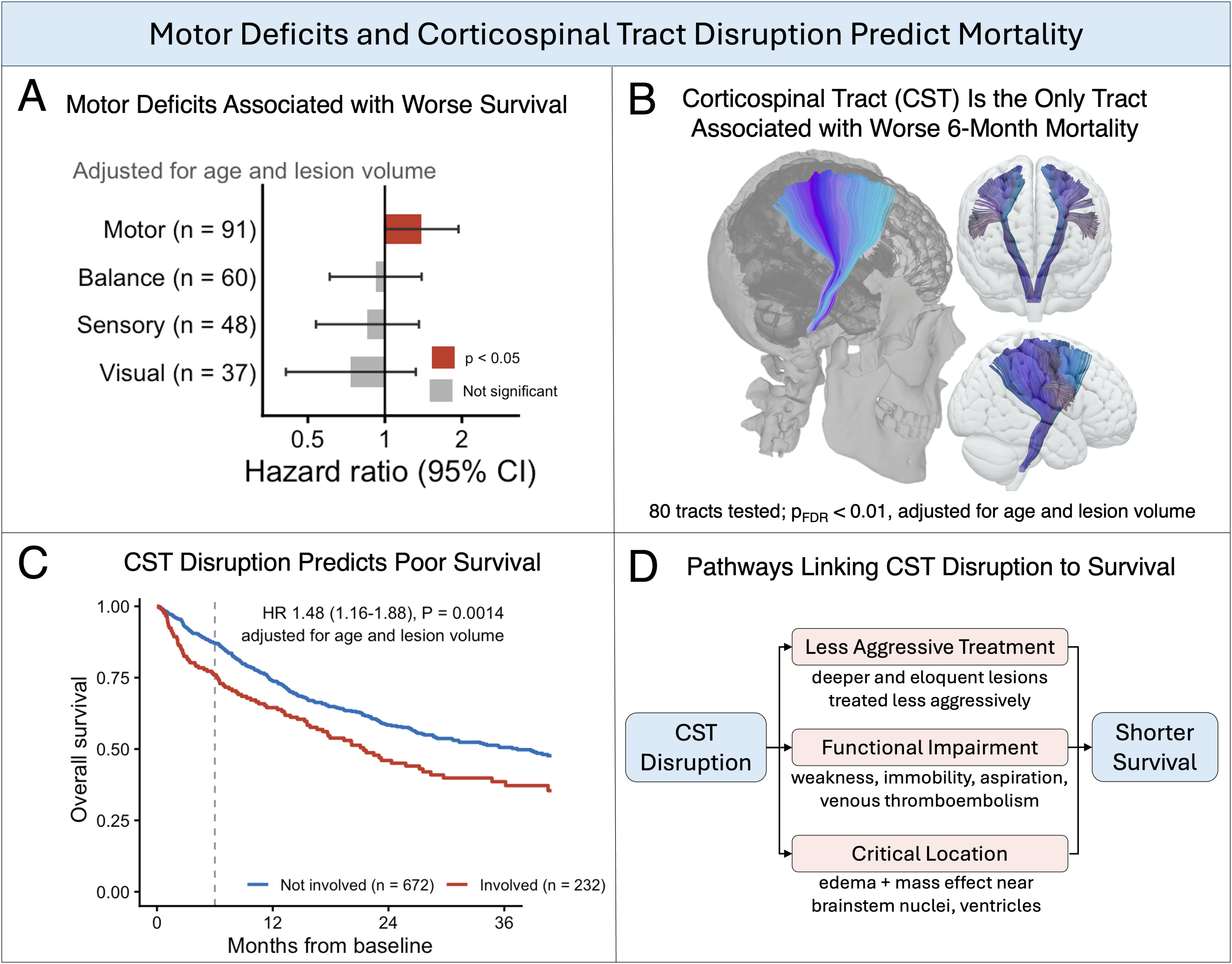
Corticospinal tract disruption and survival. **(A)** Hazard ratios for overall survival by deficit, from Cox models adjusted for age and lesion volume; red indicates p < 0.05. **(B)** Corticospinal tract (CST). Of 80 tracts tested, only the CST was associated with 6-month mortality after FDR correction (right, p_FDR_ = 0.008), adjusted for age and lesion volume. The right CST also ranked first for 12-month mortality (p = 0.002) and in a Cox model of overall survival (p_FDR_ = 0.026). **(C)** Kaplan-Meier estimates of overall survival from the index Gamma Knife treatment by CST involvement (> 5% of streamlines disrupted); the dashed line marks 6 months. The hazard ratio is from a Cox model adjusted for age and lesion volume. **(D)** Hypothesized pathways linking CST disruption to shorter survival; these were not tested in this study.

Of 80 tracts tested, only the corticospinal tract was associated with death within 6 months after adjustment for age and lesion volume (right, p_FDR_ = 0.008; left, p = 0.007, p_FDR_ = 0.14; Figure 5B). The right corticospinal tract also ranked first for 12-month mortality (odds ratio per 10% of streamlines disrupted 1.25, 95% CI 1.09-1.44, p = 0.002, p_FDR_ = 0.13) and for overall survival in a Cox model, which requires no cutoff (HR per 10% of streamlines disrupted 1.13, 95% CI 1.06-1.21, p_FDR_ = 0.026). Patients with corticospinal tract involvement (n = 232) had a median survival of 21.4 months, compared with 37.4 months without involvement (n = 672), and lower survival at 6 months (76% vs 87%; Figure 5C). After adjustment for age and lesion volume, involvement was associated with a 48% higher hazard of death (HR 1.48, 95% CI 1.16-1.88, p = 0.001), and the association persisted after adjustment for the number of lesions (HR 1.55, 95% CI 1.18-2.04, p = 0.002; n = 707 with a recorded count).

This association was not explained by motor deficits. Only 50 of the 232 patients with corticospinal tract involvement (21.6%) had a documented motor deficit. With both in the same model, involvement remained associated with survival (HR 1.43, 95% CI 1.12-1.83, p = 0.005), whereas motor deficit was attenuated (HR 1.24, 95% CI 0.89-1.75, p = 0.21). Adding involvement to a model with motor deficit, age and lesion volume improved model fit (likelihood-ratio p = 0.006), but adding motor deficit to a model with involvement did not (p = 0.22).

Corticospinal tract involvement was associated with worse performance status at treatment: KPS below 70 was more common with involvement than without (12.3% vs 4.8%; adjusted odds ratio 2.35, 95% CI 1.32-4.18), and across all tracts, corticospinal (p_FDR_ < 0.001) and parietopontine (p_FDR_ = 0.001) disruption were most strongly associated with lower KPS. However, adding KPS to the survival model changed the hazard ratio for involvement only from 1.49 to 1.40 (95% CI 1.10-1.79, p = 0.006).

The association was not explained by primary tumor type. CST involvement did not differ across primary tumor types (22% to 40%; p = 0.27), and its hazard ratio was unchanged after adjustment for primary tumor type (HR 1.54, 95% CI 1.20-1.98) or stratification by it (HR 1.49, 95% CI 1.16-1.92; n = 846), with no evidence that it differed between types (interaction p = 0.68). Adding CST involvement to a clinical model of age, KPS and primary tumor type improved model fit (likelihood-ratio p = 0.002), but improved the ranking of patients by survival only slightly (C-index, the probability that of two patients the one who died first had the higher predicted risk, 0.628 vs 0.636; difference 0.008, 95% CI −0.002 to 0.024).

Among the 254 patients who died with a recorded cause, most deaths were attributed to systemic progression (82.7%), followed by other causes (11.4%) and progression of brain metastases (5.9%), with no difference by corticospinal tract involvement for all deaths (p = 0.27) or deaths within 6 months (p = 0.67).

## DISCUSSION

In 904 patients with brain metastases, pre-treatment deficits mapped onto their expected white matter pathways, disruption scores generalized to an independent cohort, and corticospinal tract disruption was independently associated with shorter survival.

Lesion studies have historically relied on stroke, where vascular territories constrain regional sampling.^8,9^ Brain metastases offer a complementary model: they are common, arise throughout the brain, and are precisely contoured for radiosurgery. Despite causing gradual mass effect rather than acute ischemia,^13^ deficits mapped onto canonical pathways without anatomical priors and generalized externally, supporting lesion network mapping beyond stroke.

Disruption estimates require only the planning MRI and a normative atlas, so they are available at no additional cost for any patient undergoing radiosurgery. They could help clinicians anticipate deficits, counsel patients, and weigh the functional consequences of lesion location when planning surgery or radiosurgery, and the rise in deficit risk with the extent of disruption suggests that the degree of disruption, not only its presence, carries clinical information.

Corticospinal tract disruption was also associated with shorter survival, a relationship previously reported in glioblastoma^29,30^ but not in brain metastases. Prior metastasis studies relied on coarse anatomical categories, such as supratentorial versus infratentorial location or eloquent cortex, with inconsistent results.^31^ Our finding suggests that corticospinal tract disruption may mark poor prognosis across intracranial tumors generally. Several mechanisms may contribute (Figure 5D). Deep corticospinal tract lesions in the internal capsule or brainstem often limit resection and radiosurgical dose. Mass effect from deep or infratentorial lesions can raise intracranial pressure or obstruct CSF flow, causing neurological death.^4^ Undocumented subtle motor deficits may lower performance status, limiting systemic therapy eligibility and survival;^2,3^ accordingly, symptomatic motor cortex metastases carry worse survival than incidental ones.^32^ Current prognostic indices include performance status but not location;^33^ adding location measures warrants prospective evaluation.

No tract associations with memory or cognitive deficits survived correction, although the strongest, between fornix disruption and memory deficits, is consistent with the fornix’s role in hippocampal circuitry^34^ and prior lesion network mapping in stroke.^35^ These domains are poorly captured by routine documentation, so the null results more likely reflect insensitive ascertainment than the absence of a structural basis; studies with formal neurocognitive testing are needed.

### Limitations

First, disruption was estimated from a normative connectome rather than from each patient’s diffusion imaging, so it cannot capture individual anatomy or the displacement of tracts by tumor and edema. Second, deficits were taken retrospectively from routine documentation and coded as absent if not documented, which likely underestimates subtle deficits, particularly in memory and cognition. Third, lesion masks excluded peritumoral edema, deficits could not be definitively attributed to any one lesion in patients with multiple metastases, and disruption was modeled identically across primary histologies, whose patterns of local invasion may differ. Fourth, the external cohort was small, and only motor and balance deficits were prevalent enough to test. Finally, the corticospinal tract was identified and its association with survival estimated in the same cohort, without adjustment for extracranial disease burden or subsequent treatment; these findings are hypothesis-generating.

## CONCLUSION

White matter disruption estimated from routine radiosurgery planning imaging maps neurological deficits in patients with brain metastases onto expected anatomical pathways, generalizes to an independent cohort, and identifies corticospinal tract disruption as a marker of shorter survival.

## Data Availability

NYUMets and PROTEAS datasets are publicly available and de-identified,16,25 so their analysis required no institutional review board (IRB) approval. Code for disruption mapping and all analyses will be made available on GitHub upon publication.

https://datacatalog.med.nyu.edu/dataset/10624

## Abbreviations

AUC: area under the receiver operating characteristic curve
BM: brain metastasis
CI: confidence interval
CST: corticospinal tract
FDR: false discovery rate
HCP: Human Connectome Project
HR: hazard ratio
KPS: Karnofsky performance status
MNI: Montreal Neurological Institute
MRI: magnetic resonance imaging
RR: risk ratio

